# Visual Dependence and Visual Vertigo: Distinct Associations with Balance and Falls in Older Adults

**DOI:** 10.64898/2026.12.22.26371211

**Authors:** Yuxiao Li, Zaeem Hadi, Rebecca M Smith, Barry M Seemungal, Adolfo M Bronstein, Toby J Ellmers

## Abstract

Visual dependence—quantified psychophysically as an individual’s reliance on visual cues for spatial orientation/balance—and visual vertigo (i.e., self-reported dizziness during visually complex environments) are often assumed to reflect a shared disturbance of visual–vestibular integration. However, the true extent of their overlap, and their respective relevance to balance and fall-risk within later life, is unclear. We examined their prevalence, overlap, and associations with postural stability and 6-month prospective falls in a cohort of 170 older adults (mean age 74.9 years; 82% female). At baseline, participants completed rod-and-disk testing (validated psychophysical assessment of visual dependence) and the Visual Vertigo Analogue Scale. Postural sway velocity was quantified using wearable inertial sensors during standing with eyes open and closed on firm and foam surfaces, and perceived stability was rated after each trial. Falls were recorded prospectively over 6-months. Visual vertigo was experienced by 19.4% of the sample, and was not associated with visual dependence. The two measures also showed limited overlap with respect to behavioural outcomes. Visual vertigo was independently associated with greater balance vigilance and fear of falling, whereas visual dependence was associated with older age and female sex. In mixed-effects analyses, higher visual dependence was associated with greater sway velocity during eyes-closed standing on foam (mean difference=0.12 m/s, 95% CI: 0.07 to 0.17, *p*<0.001), but not with perceived stability. Visual vertigo was associated with greater overall sway velocity (adjusted *p*=0.02) and markedly lower perceived (i.e. self-reported) stability across all standing conditions (adjusted *p*<0.001). Follow-up was completed by 166 participants (97.6%), of whom 50 (30.1%) fell. In a multivariable model (adjusted for key covariates), greater visual dependence independently predicted 6-month falls (aOR, 95% CI: 1.25, 1.01–1.54; *p*=0.04), whereas visual vertigo did not (aOR, 95% CI: 1.41, 0.60–3.35; *p*=0.43). Visual dependence and visual vertigo therefore represent distinct constructs with different clinical correlates. Visual dependence, which indexes multisensory integration, was associated with vestibular-dependent postural instability and predicted falls. Visual vertigo instead aligned with balance vigilance, subjective instability and fear of falling, resembling mechanisms proposed in functional dizziness. Distinguishing sensory weighting from symptom experience may improve fall-risk assessment in older adults and other balance-impaired populations.

## Introduction

Ageing is accompanied by changes in the integration of visual, vestibular, and somatosensory inputs for postural control ^1^. Within this multisensory framework, visual dependence refers to laboratory-based or experimental measures of over-reliance on visual information, compared with vestibular and proprioceptive cues, for spatial orientation and balance ^2,3^. Visual dependence tends to increase in later life ^4,5^ and has been linked to impaired balance and greater fall risk ^4,6–10^, as well as poorer symptom recovery after vestibular neuritis ^11,12^. It has also been proposed as a contributor to visually induced self-reported dizziness symptoms in complex visual environments or during visual motion (e.g., supermarket aisles, escalators, or traffic). Such symptoms are often labelled as “visual vertigo” or “visually-induced dizziness” ^13–15^. Visual dependence thus indexes central multisensory weighting for spatial orientation, whereas visual vertigo reflects how such sensory challenges are consciously experienced (and the vestibular symptoms that they trigger).

Links between visual dependence and visual vertigo have been described across peripheral and central vestibular disorders ^14,16^. However, the two constructs may not align closely, as visual dependence is typically measured using psychophysical measures of visual bias in perceived verticality ^17^, whereas visual vertigo is assessed as a (patient reported) subjective symptom experience ^18^. Such a dissociation has been reported after traumatic brain injury, potentially suggesting that subjective symptoms and objective sensory dysfunction may become uncoupled when central sensory integration is altered ^19^. Although studies in patients with chronic dizziness suggest that self-reported visual vertigo severity does not necessarily align with psychophysical measures of visual dependence ^20,21^, less is known about whether these measures show different associations with clinically-relevant outcomes, such as postural instability and falls. This distinction may be particularly relevant in later life, where dizziness and vertigo symptoms are not always explained by peripheral vestibular abnormalities, and are increasingly linked to central changes such as cerebral small vessel disease ^22–26^. Indeed, evidence on prevalence of visual vertigo in older adults, and its relationship with postural instability and falls, remains limited, as most prior studies have focused on visually induced dizziness in younger or middle-aged clinical samples ^14,15,27^. Whether visual vertigo and visual dependence overlap in later life, and whether they have shared or distinct associations with balance and falls, remains unclear.

In this study, we aimed to (i) describe the prevalence, associated factors, and overlap between visual dependence and visual vertigo in community-dwelling older adults; (ii) compare their associations with objective and subjective postural stability; and (iii) compare their prospective associations with 6-month falls. Based on research conducted in other clinical populations ^20,21^, we hypothesised that the two constructs would show limited overlap. Specifically, we predicted that visual dependence would be associated with increased fall risk, potentially via impaired objective balance, whereas visual vertigo would show stronger associations with perceived imbalance than with objective imbalance or prospective falls.

## Materials and Methods

### Study population

This was a community-based cohort study with cross-sectional baseline assessments and prospective 6-month falls follow-up. Participants were recruited from local older adult groups through newsletters and mailing lists between April and December 2024. Eligibility criteria were age ≥60 years, consent to participate, able to walk 7 metres independently (without a walking aid), and sufficient vision and hearing to complete the assessments. We excluded individuals if they (1) were diagnosed with a neurological or vestibular disorder; (2) had major cognitive impairment, defined as a Montreal Cognitive Assessment (MoCA) score < 18 ^28^; or (3) had any condition that prevented safe completion of the balance and walking assessments. All participants provided written informed consent prior to participation, and the study was approved by East of England – Essex Research Ethics Committee (IRAS ID: 324021).

The sample size was determined for the parent prospective cohort study ^29^ based on a planned multivariable logistic regression of 6-month falls, requiring approximately 160 participants with follow-up data; the present secondary analysis included all participants with relevant data.

### Visual Dependence

Visual dependence was assessed using a laptop-based rod-and-disk test ^30^ (available at https://www.imperial.ac.uk/media/imperial-college/medicine/brain-sciences/RodAndDisk-(1).zip; **Figure 1A**). This test featured a 6 cm white luminous rod presented on a black background within a central circular region (diameter 6 cm), with the surrounding central area consisting of randomly distributed off-white dots. For each trial, the rod was initially rotated to a random angle relative to true vertical. Participants were seated upright in front of the laptop and viewed the screen through a deep viewing cone in a dark room to minimise extraneous visual cues. Participants were then asked to rotate the rod, using keyboard controls and without time constraints, until it corresponded to what they perceived as vertical. Each participant completed 12 trials in each of three conditions, which were administered in the same fixed order for all participants: (1) static dot background, (2) clockwise rotating dot pattern, and (3) counterclockwise rotating dot pattern. In the rotating conditions, the dot pattern moved at 30°/s in the corresponding direction.

**Figure 1.**
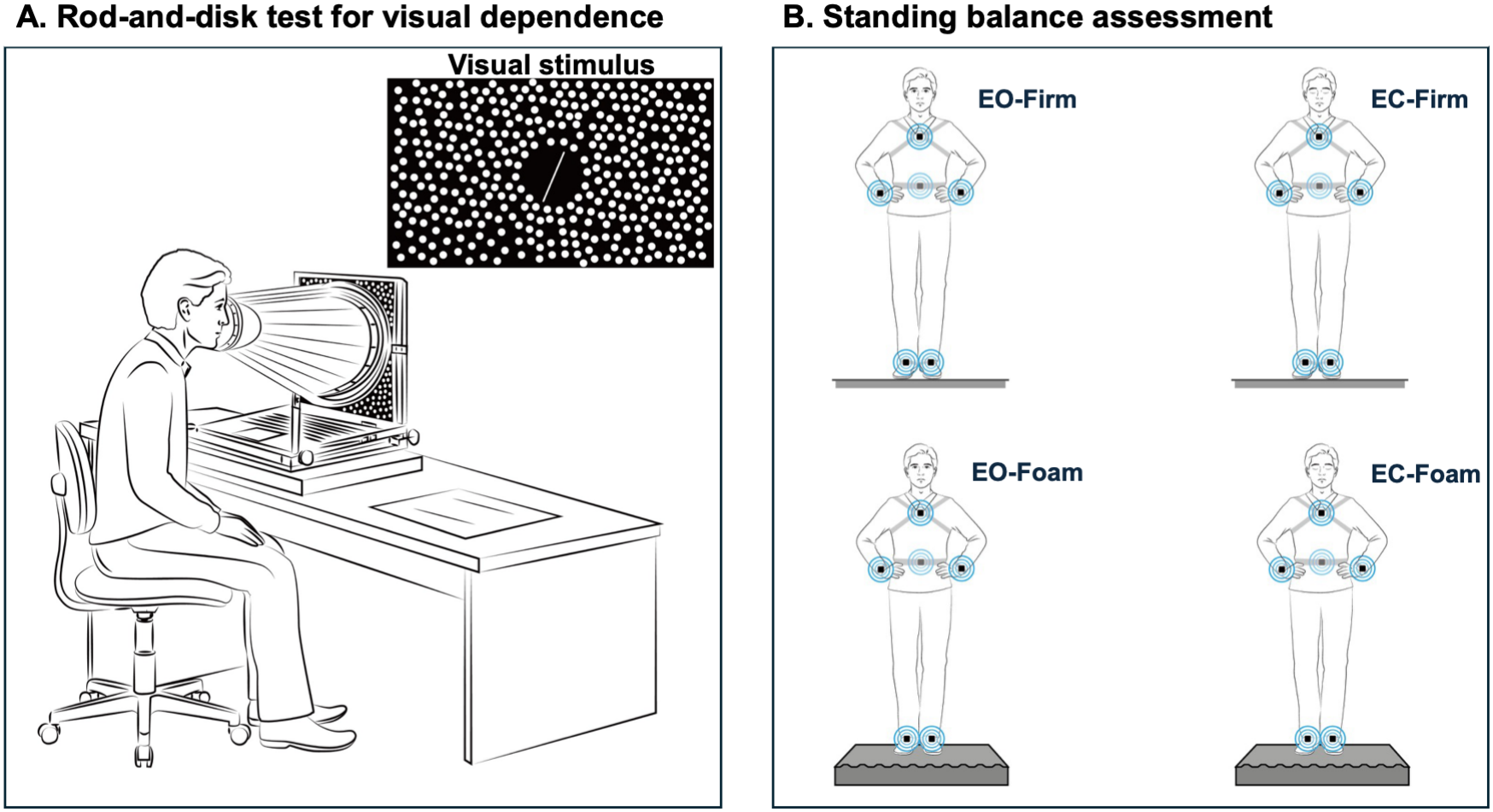
Experimental setup for assessment of visual dependence and balance. (A) Visual dependence was assessed using a rod-and-disk psychophysical task. Participants judged perceived verticality under three visual background conditions: static, clockwise rotation, and counterclockwise rotation. (B) Standing balance was assessed using six wearable sensors (wrists, sternum, lower lumbar, and feet) during quiet standing under four sensory conditions: eyes open on a firm surface (EO-Firm), eyes closed on a firm surface (EC-Firm), eyes open on foam (EO-Foam), and eyes closed on foam (EC-Foam).

On each trial, the subjective visual vertical (SVV) error was defined as the angular deviation (in degrees) of the adjusted rod from the true gravitational vertical. Absolute errors were used for all analyses. For each participant, ***static SVV error*** was calculated as the mean absolute error across trials in the static condition. ***Dynamic SVV error*** was calculated as the mean absolute error across trials in the clockwise and counterclockwise rotating conditions. Following previously described methods that use visually induced rod tilt as a measure of visual dependence ^11,12,30^, the visual dependence score in our study was defined as:

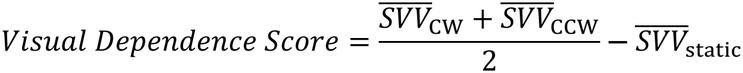

Higher visual dependence scores therefore indicate greater visual dependence.

### Visual vertigo

Visual vertigo was assessed using the validated Visual Vertigo Analogue Scale (VVAS) ^18^. Participants were instructed to rate visually induced symptoms, including dizziness, vertigo, or imbalance, experienced in 9 visually challenging everyday situations by marking a 10cm visual analogue line for each item, scored at 0 (“no dizziness”) and 10 (“most dizziness”). The total VVAS score was summed scores across all 9 items, with higher scores indicating greater visually induced dizziness.

### Balance performance

Postural instability was assessed via APDM wearable inertial sensors ^31^ during quiet standing under four conditions: firm surface with eyes open, firm surface with eyes closed, foam surface with eyes open, and foam surface with eyes closed (**Figure 1B**). Each trial lasted 30 seconds. A trained nurse stood behind participants for safety monitoring, and participants were reassured that appropriate support would be provided to prevent falls. Mean sway velocity was derived using validated algorithms within the Mobility Lab software platform ^32^. After each standing balance trial, participants rated their perceived stability and fear of falling using separate 0–10 numerical rating scales ^33^. For perceived stability, 0 indicated “so unstable I would fall” and 10 indicated “completely stable”. For fear of falling, 0 indicated “not at all fearful” and 10 indicated “completely fearful”.

### Prospective falls follow-up

Participants were provided with a falls diary and were instructed to record any fall events during the subsequent 6 month after baseline. Every 3 months, members of research team contacted participants by email or telephone to verify diary entries and minimise missing fall events. A fall was defined, consistent with the World Health Organization, as an unexpected event in which the participant came to rest on the ground, floor, or a lower level ^34^.

### Other variables

The following demographic and medical history were collected at baseline: age, sex, ethnicity (white vs. non-white), walking exercise ≥1 per week, prior falls and dizziness history in last 12 months, ≥2 comorbidities (history of physician-diagnosed chronic conditions, including hypertension, diabetes mellitus, hyperlipidaemia, cerebro-cardiovascular disease, chronic respiratory disease, arthritis, osteoporosis, urinary incontinence, stroke/TIA), polypharmacy (≥4 medications or not). In addition, participants completed a set of validated questionnaires. Anxiety symptoms were assessed using the Hospital Anxiety and Depression Scale – Anxiety subscale (HADS-A) ^35^, concerns about falling using the Short Falls Efficacy Scale-International (FES-I) ^36^, vigilant attention directed towards monitoring/controlling balance (“balance vigilance”) using the Balance Vigilance Questionnaire (BVQ) ^37^, dizziness-related handicap using the Dizziness Handicap Inventory (DHI) ^38^, and global cognitive function using the Montreal Cognitive Assessment (MoCA) ^28^.

Vestibulo-ocular reflex (VOR) thresholds and vestibular perceptual thresholds were measured by yaw-plane chair rotations as measures of peripheral and higher-order vestibular function, respectively (for further details, see ^19,29,39^). Ankle vibration thresholds (as a proxy for lower limb somatosensory function) were measured using a calibrated tuning fork (64 HZ) at the medial malleolus ^40,41^. Functional mobility and lower-limb strength were also calculated using instrumented versions of the Timed-Up and Go (TUG) and 5-time sit-to-stand test, respectively (calculated using the same Mobility Lab algorithm described above). Visual contrast sensitivity was measured using the Pelli–Robson chart ^42^, in which participants identified letters presented in progressively decreasing contrast (measured due to established associations with fall-risk ^43^). Scores were recorded based on the lowest contrast level at which at least two of three letters were correctly identified.

### Statistical analysis

All analyses were conducted using R software (Version 4.4.2). Prior to analysis, the normality of continuous variables was assessed using the Shapiro-Wilk test. Continuous variables were summarised as mean (standard deviation, SD) when normally distributed or median (interquartile range, IQR) otherwise. Categorical variables were presented as counts and percentages. A two-sided *p* < 0.05 was considered statistically significant.

Visual dependence was categorised into higher and lower groups using k-means clustering (k=2; silhouette score=0.45) for analyses of postural stability in Aim 2. As no established clinical cutoffs are available for older adults, these data-driven groups were used to characterise relative differences within the present sample and should not be interpreted as clinically validated categories. For Aim 3, visual dependence was analysed as a continuous variable. Given the high proportion of zero VVAS scores (i.e. no visual vertigo experienced), visual vertigo was analysed as a binary variable (VVAS>0 *vs.* 0) throughout, in line with prior work ^44^.

For ***Aim 1 (prevalence and overlap of visual dependence and visual vertigo)***, construct overlap was assessed using Fisher’s exact test (visual dependence prevalence by visual vertigo group) and the Mann-Whitney U test (continuous visual dependence scores by visual vertigo status). Factors associated with visual dependence and visual vertigo were examined using multivariable linear and logistic regression, respectively, with covariates selected a priori based on clinical relevance and prior associations with visual dependence and dizziness in older adults ^14,22,23,25,45,46^. The visual dependence model included age, sex, ankle vibration threshold, anxiety (HADS-A), vestibular perceptual threshold, and visual contrast sensitivity; the visual vertigo model included age, sex, ankle vibration threshold, anxiety (HADS-A), perceived balance vigilance (Balance-VQ), and cognitive function (MoCA). Holm–Bonferroni adjustment was applied separately within three prespecified families: the two overlap tests, the visual dependence model coefficients, and the visual vertigo model coefficients.

For ***Aim 2 (associations with objective and subjective postural stability)***, cross-sectional associations of visual dependence and visual vertigo with sway velocity and perceived stability were examined using linear mixed models, with group (high vs. low visual dependence; with vs. without visual vertigo), standing condition (EO-Firm, EC-Firm, EO-Foam, EC-Foam), and their interaction as fixed effects, and with participant as a random effect. Separate models were fitted for each outcome. Holm-Bonferroni adjustment was applied across the two prespecified outcomes separately for the group effects and group-by-condition interaction effects within each exposure ^47^. Where adjusted interactions were significant, post-hoc between-group comparisons were conducted with Holm-Bonferroni adjustment within each standing condition. Fear of falling was examined as an exploratory outcome using the same modelling framework; post-hoc between-group comparisons following significant interactions were adjusted across the standing conditions using the Holm-Bonferroni method. Sensitivity analyses adjusting for age and sex yielded consistent results (**Supplementary Table S4**).

For ***Aim 3 (prospective associations with 6-month falls)***, visual dependence (continuous) and visual vertigo (binary) were entered simultaneously into a prespecified multivariable logistic regression model adjusted for key covariates associated with prospective falls (age, sex, prior falls and TUG). Fall-related injuries were not analysed because of the limited number of events (n=29). A sensitivity analysis additionally adjusted for VOR thresholds to assess whether associations were independent of peripheral vestibular reflex function.

## Results

### Baseline characteristics of participants

A total of 170 community-dwelling older adults participated in the study (**Table 1**). The mean age was 74.9±6.1 years (range 62–88) and 81.8% were women. At baseline, 38.8% (66/170) reported fall history and 33.5% (57/170) reported dizziness in the past 12 months. Of those reporting dizziness, 26.3% (15/57) exhibited orthostatic hypotension. The median TUG duration was 12.49s (IQR: 10.65, 15.04).

**Table 1.** Baseline characteristics of participants stratified by visual dependence and visual vertigo status.

| **Variable** | **All**<br>(n = 170) | **Low VD**<br>(n = 83; 48.8%) | **High VD**<br>(n = 87; 51.2%) | ***p* value<sup>a</sup>** | **Without VV**<br>(n = 137; 80.6%) | **With VV**<br>(n = 33; 19.4%) | ***p* value<sup>b</sup>** |
|---|---|---|---|---|---|---|---|
| **Demographic and health-related variables** |  |  |  |  |  |  |  |
| Age (years), mean ± SD | 74.9 ± 6.1 | 73.6 ± 6.1 | 76.2 ± 5.9 | 0.006 | 74.92 ± 6.18 | 74.91 ± 5.88 | 0.99 |
| Female sex, n (%) | 139 (81.8%) | 62 (74.7%) | 77 (88.5%) | 0.02 | 115 (83.9%) | 24 (72.7%) | 0.13 |
| BMI (kg/m<sup>2</sup>), mean ± SD | 25.78 ± 4.68 | 25.93 ± 5.00 | 25.65 ± 4.39 | 0.71 | 25.78 ± 4.86 | 25.82 ± 3.93 | 0.96 |
| Ethnicity: White, n (%) | 159 (93.5%) | 76 (91.6%) | 83 (95.4%) | 0.31 | 131 (95.6%) | 28 (84.8%) | 0.04 |
| Walking exercises ≥1/week, n (%) | 148 (87.1%) | 71 (85.5%) | 77 (88.5%) | 0.57 | 120 (87.6%) | 28 (84.8%) | 0.77 |
| ≥2 comorbidities, n (%) | 77 (45.3%) | 38 (45.8%) | 39 (44.8%) | 0.90 | 55 (40.1%) | 22 (66.7%) | 0.006 |
| Polypharmacy (≥4), n (%) | 41 (24.1%) | 22 (26.5%) | 19 (21.8%) | 0.48 | 28 (20.4%) | 13 (39.4%) | 0.02 |
| **Dizziness and falls-related symptoms** |  |  |  |  |  |  |  |
| Falls in past 12 months, n (%) | 66 (38.8%) | 26 (31.3%) | 40 (46.0%) | 0.05 | 52 (38.0%) | 14 (42.4%) | 0.64 |
| FES-I score, median (IQR) | 9.00 (8.00, 11.00) | 9.00 (8.00, 10.00) | 9.00 (8.00, 11.00) | 0.29 | 9.00 (7.00, 10.00) | 11.00 (10.00, 14.00) | <0.001 |
| Balance-VQ score, median (IQR) | 15 (9, 20) | 16 (9, 20) | 15 (8, 20) | 0.80 | 13 (8, 19) | 20 (16.5, 21.5) | <0.001 |
| Dizziness in past 12 months, n (%) | 57 (33.5%) | 29 (34.9%) | 28 (32.2%) | 0.70 | 24 (17.5%) | 33 (100.0%) | <0.001 |
| Orthostatic hypotension, n (%) | 15 (9.2%) | 6 (7.6%) | 9 (10.7%) | 0.49 | 13 (9.8%) | 2 (6.7%) | 0.74 |
| DHI score, median (IQR) | 0.00 (0.00, 1.50) | 0.00 (0.00, 5.00) | 0.00 (0.00, 0.00) | 0.84 | 0.00 (0.00, 0.00) | 18 (11, 30) | <0.001 |
| VVAS score, median (IQR) | 0.00 (0.00, 0.00) | 0.00 (0.00, 0.00) | 0.00 (0.00, 0.00) | 0.44 | 0.00 (0.00, 0.00) | 13 (3.5, 27.5) | <0.001 |
| **Neuropsychological and sensory function** |  |  |  |  |  |  |  |
| MoCA score, median (IQR) | 28.00 (27.00, 29.00) | 28.00 (27.00, 29.00) | 28.00 (27.00, 29.00) | 0.11 | 29.00 (27.00, 29.00) | 28.00 (26.00, 28.00) | 0.006 |
| HADS-A score, median (IQR) | 4.00 (1.00, 6.00) | 4.00 (2.00, 5.00) | 4.00 (1.00, 7.00) | 0.78 | 3.00 (1.00, 5.00) | 4.00 (3.00, 8.00) | 0.02 |
| Self-reported vision, n (%) |  |  |  | 0.23 |  |  | 0.57 |
| Good | 81 (47.9%) | 42 (51.2%) | 39 (44.8%) |  | 67 (49.3%) | 14 (42.4%) |  |
| Average | 72 (42.6%) | 30 (36.6%) | 42 (48.3%) |  | 55 (40.4%) | 17 (51.5%) |  |
| Poor | 16 (9.5%) | 10 (12.2%) | 6 (6.9%) |  | 14 (10.3%) | 2 (6.1%) |  |
| Contrast sensitivity, median (IQR) | 1.95 (1.95, 1.95) | 1.95 (1.95, 1.95) | 1.95 (1.65, 1.95) | 0.29 | 1.95 (1.95, 1.95) | 1.95 (1.65, 1.95) | 0.52 |
| Ankle vibration threshold, median (IQR) | 6.50 (5.00, 8.00) | 6.50 (5.12, 8.00) | 6.75 (4.75, 8.00) | 0.80 | 7.00 (5.00, 8.00) | 6.00 (3.50, 7.50) | 0.05 |
| **Vestibular, balance and functional mobility** |  |  |  |  |  |  |  |
| VOR threshold (°/s), median (IQR) | 4.19 (2.45, 6.46) | 4.14 (2.45, 6.63) | 4.23 (2.49, 6.30) | 0.93 | 4.14 (2.36, 6.35) | 4.84 (2.70, 6.64) | 0.46 |
| VPT (°/s<sup>2</sup>), median (IQR) | 1.71 (0.98, 2.54) | 1.28 (0.94, 2.13) | 2.05 (1.05, 3.04) | 0.01 | 1.61 (0.93, 2.35) | 2.09 (1.18, 3.38) | 0.07 |
| Visual dependence (°), mean ± SD | 2.91 ± 1.78 | 1.42 ± 0.79 | 4.34 ± 1.20 | <0.001 | 2.89 ± 1.83 | 3.02 ± 1.58 | 0.68 |
| SVV bias (°), mean ± SD | 0.76 ± 0.66 | 0.78 ± 0.66 | 0.74 ± 0.66 | 0.70 | 0.77 ± 0.68 | 0.69 ± 0.54 | 0.45 |
| TUG duration (s), median (IQR) | 12.49 (10.65, 15.04) | 12.44 (10.51, 15.19) | 12.70 (10.84, 14.98) | 0.89 | 12.19 (10.48, 14.66) | 13.37 (11.57, 15.46) | 0.09 |
| 5-times Sit-to-Stand (s), median (IQR) | 16.70 (13.89, 19.90) | 16.05 (13.49, 20.57) | 16.77 (14.70, 19.11) | 0.73 | 15.84 (13.62, 18.96) | 19.34 (16.73, 21.96) | 0.002 |
| Sway velocity, EO-Foam (m/s), median (IQR) | 0.16 (0.11, 0.21) | 0.15 (0.11, 0.20) | 0.16 (0.11, 0.21) | 0.61 | 0.15 (0.11, 0.19) | 0.17 (0.12, 0.25) | 0.13 |
| Sway velocity, EC-Foam (m/s), median (IQR) | 0.25 (0.18, 0.38) | 0.21 (0.16, 0.33) | 0.29 (0.21, 0.45) | <0.001 | 0.25 (0.17, 0.36) | 0.29 (0.21, 0.49) | 0.07 |

**<sup>a</sup>***p* value compares Low visual dependence (VD) versus High VD; <sup>b</sup>*p* value compares participants without and with visual vertigo (VV); all p values are descriptive and were not adjusted for multiple comparisons. Abbreviations: BMI, Body Mass Index; FES-I, Falls Efficacy Scale–International; Balance-VQ, Balance Vigilance Questionnaire; DHI, Dizziness Handicap Inventory; VVAS, Visual Vertigo Analogue Scale; MoCA, Montreal Cognitive Assessment; HADS-A, Hospital Anxiety and Depression Scale – Anxiety subscale; VOR, Vestibulo-ocular Reflex; VPT, Vestibular Perceptual Threshold; SVV, Subjective Visual Vertical; TUG, Timed Up and Go; EO, Eyes Open; EC, Eyes Closed; IQR, Interquartile Range.

### Visual dependence and visual vertigo: prevalence, associated factors, and their overlap

K-means clustering classified participants into two groups: low visual dependence (n=83, 48.8%; rod-and-disk score: 1.42 ± 0.79°) and high visual dependence (n=87, 51.2%; 4.34 ± 1.20°) (**Supplementary Figure S1**). Baseline characteristics by visual dependence group are presented in **Table 1**. In multivariable linear regression, older age (β, 95% CI: 0.08, 0.03–0.13, adjusted *p*=0.02) and female sex (β, 95% CI: 1.09, 0.38–1.80, adjusted *p*=0.02) were independently associated with higher visual dependence. Ankle vibration threshold, anxiety (HADS-A), vestibular perceptual threshold, and contrast sensitivity, were not significantly associated with visual dependence (all adjusted *p*≥0.30; **Table 2**).

**Table 2.** Factors associated with visual dependence and visual vertigo Visual dependence (continuous, linear regression)

| **Visual dependence** (continuous, linear regression) |  |  |
| **Variable** | **β coefficient (95% CI)** | ***Adjusted p*** |
|---|---|---|
| Age (years) | 0.08 (0.03, 0.13) | 0.02 |
| Sex (female vs. male) | 1.09 (0.38, 1.80) | 0.02 |
| Ankle vibration threshold | 0.04 (-0.11, 0.19) | 1.00 |
| HADS-A score | 0.02 (-0.06, 0.09) | 1.00 |
| Vestibular perceptual threshold (°/s<sup>2</sup>) | 0.14 (-0.01, 0.29) | 0.30 |
| Contrast sensitivity | -0.13 (-2.17, 1.91) | 1.00 |
| **Visual vertigo** (yes/no; logistic regression) |  |  |
| **Variable** | **OR (95% CI)** | ***Adjusted p*** |
| Age (years) | 0.95 (0.88, 1.04) | 0.83 |
| Sex (female vs. male) | 0.60 (0.21, 1.81) | 0.83 |
| Ankle vibration threshold | 0.87 (0.69, 1.08) | 0.81 |
| HADS-A score | 1.05 (0.94, 1.16) | 0.83 |
| Balance-VQ score | 1.13 (1.06, 1.22) | 0.002 |
| MoCA score | 0.80 (0.63, 1.01) | 0.29 |

β coefficients and odds ratios (ORs) were obtained from multivariable regression models, with each estimate adjusted for the other covariates in the corresponding model. *P* values were adjusted using the Holm–Bonferroni method across the prespecified predictor tests within each regression model.
Abbreviation: HADS-A, Hospital Anxiety and Depression Scale – Anxiety subscale, Balance-VQ, Balance Vigilance Questionnaire; MoCA, Montreal Cognitive Assessment.

Visual vertigo (VVAS>0) was reported by 33/170 participants (19.4%), representing 57.9% (33/57) of those who reported any-type dizziness in the past 12 months. Baseline characteristics of participants according to visual vertigo status are summarised in **Table 1**. In multivariable logistic regression, only higher Balance-VQ score was independently associated with increased odds of visual vertigo (OR, 95% CI: 1.13, 1.06–1.22, adjusted *p*=0.002). Age, sex, ankle vibration threshold, anxiety (HADS-A), and cognitive function (MoCA) were not significantly associated with visual vertigo (all adjusted *p*≥0.29; **Table 2)**.

Visual vertigo was present in a minority of participants across both visual dependence groups: 16.9% (n=14) in the low visual dependence group and 21.8% (n=19) in the high visual dependence group (OR, 95% CI: 1.38, 0.60–3.22, adjusted *p*=0.89; **Figure 2A**). Continuous visual dependence scores did not differ significantly between participants with and without visual vertigo, although the median value was slightly higher in those with visual vertigo (median [IQR]: 3.17 [1.88, 4.17] *vs.* 2.87 [1.46, 4.08], adjusted *p*=0.89; **Figure 2B**). Together, these analyses provided no statistical evidence that rod-and-disk visual dependence scores were associated with the VVAS-defined visual vertigo.

**Figure 2.**
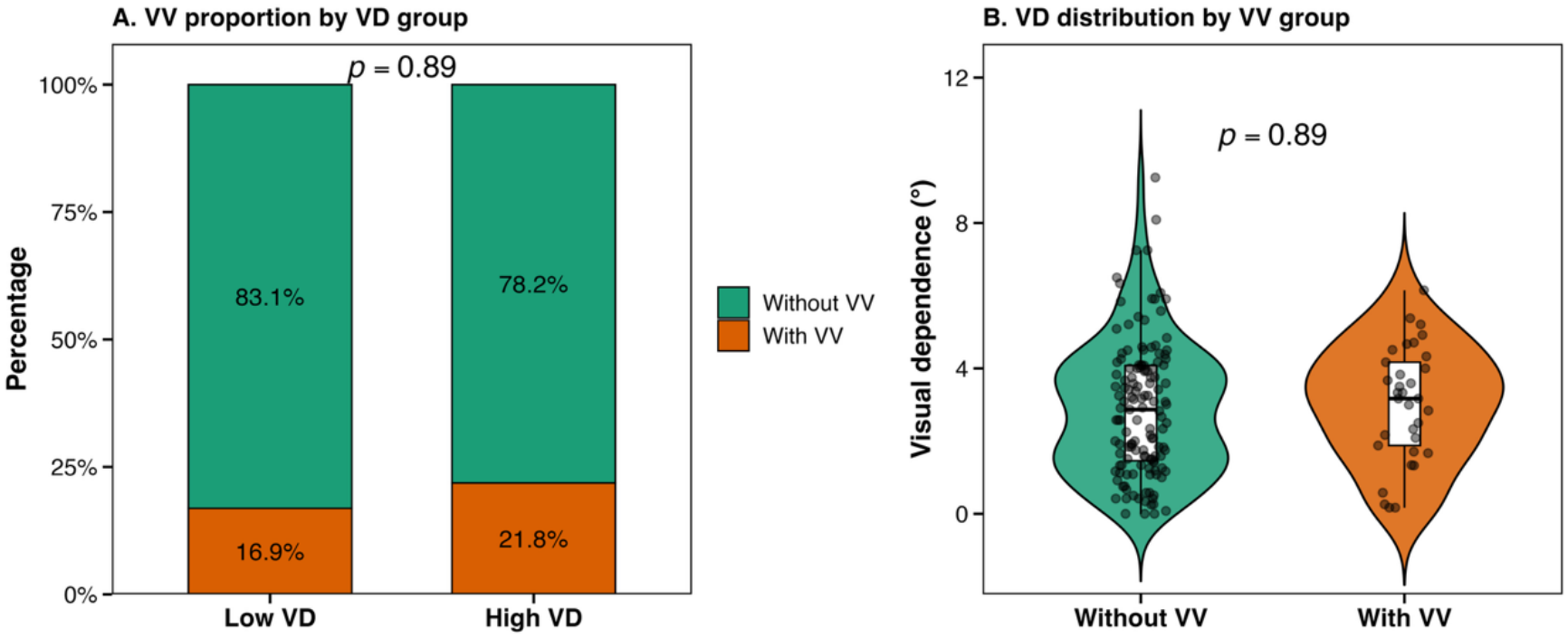
Relationship between visual dependence and visual vertigo. (A) Proportion of participants with and without visual vertigo (VV) in the low and high visual dependence (VD) groups. (B) Distribution of continuous VD by VV status. Violin plots represent the data distribution, boxplots indicate the median and interquartile range, and points represent individual participants.

### Visual dependence, visual vertigo, and objective–subjective postural stability

For visual dependence, linear mixed models showed no overall group differences in sway velocity (F=2.65, adjusted *p*=0.21). However, a significant group-by-condition interaction indicated that the association between visual dependence and sway velocity varied across standing conditions (F=6.38, adjusted *p*<0.001; **Supplementary Table S1**). Post-hoc comparisons showed significantly greater sway velocity in the high visual dependence group under the eyes-closed foam condition only (mean difference=0.12 m/s, 95% CI: 0.07 to 0.17, *p*<0.001), with no differences in the remaining conditions (all adjusted *p*≥0.89; **Supplementary Table S2** and **Figure 3A**). There was no evidence of either an overall visual dependence group difference in perceived stability or a group-by-condition interaction (F=0.05, adjusted *p*=0.99; **Supplementary Table S1** and **Figure 3C**).

**Figure 3.**
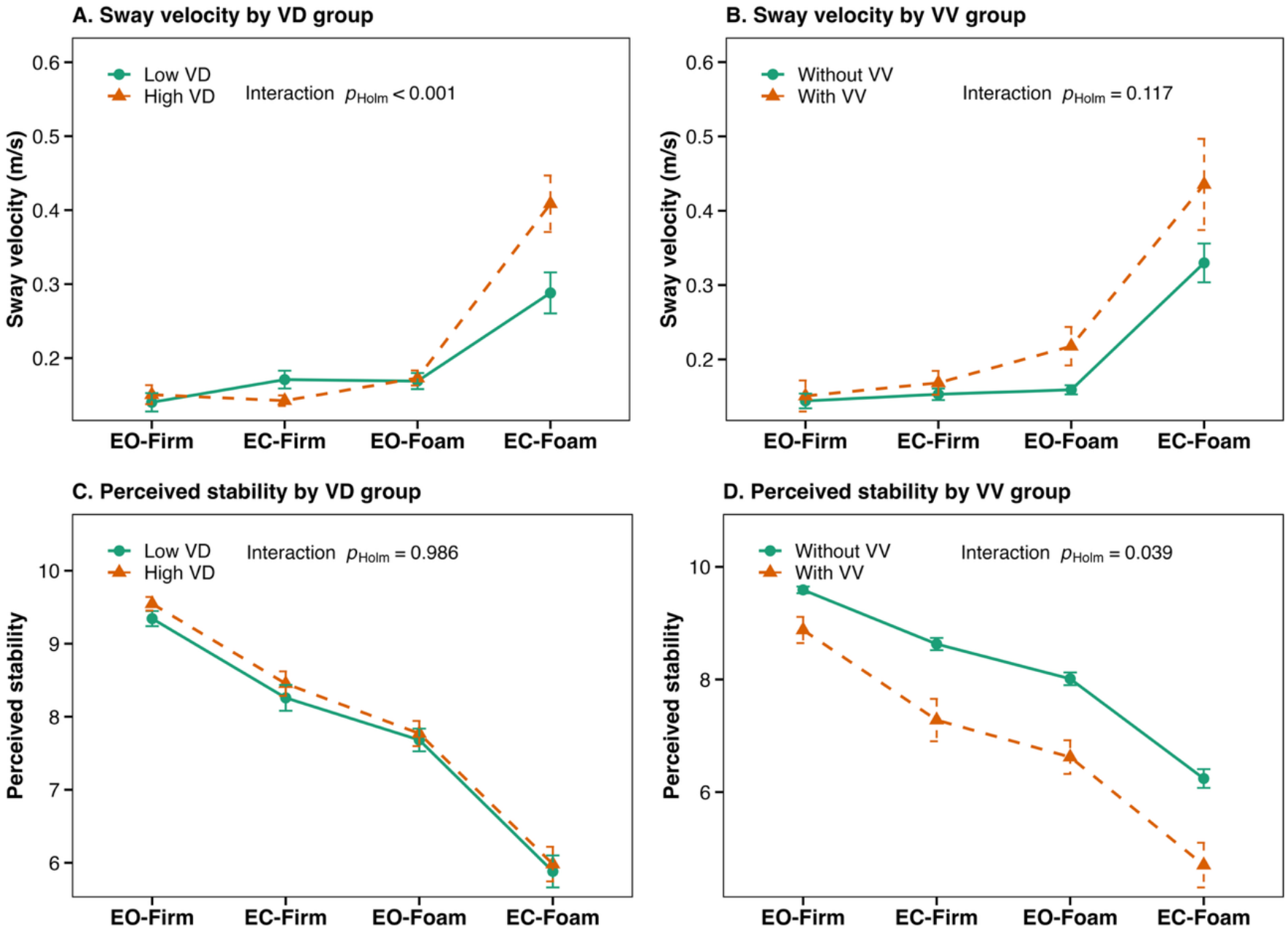
Objective and subjective postural instability according to visual dependence and visual vertigo status. (A) Sway velocity and (B) perceived instability across the four standing conditions in the low- and high-visual-dependence (VD) groups. (C) Sway velocity and (D) perceived instability across the four conditions in participants with and without visual vertigo (VV). Standing conditions comprised eyes open on a firm surface (EO-Firm), eyes closed on a firm surface (EC-Firm), eyes open on foam (EO-Foam), and eyes closed on foam (EC-Foam). Error bars indicate standard errors of the mean.

For visual vertigo, participants with visual vertigo showed greater overall sway velocity (group effect: F=5.38, adjusted *p*=0.02), with no evidence of a group-by-condition interaction (F=1.97, adjusted *p*=0.12; **Supplementary Table S1** and **Figure 3B**). Participants with visual vertigo also reported lower perceived stability (that is, higher instability) across standing conditions (group effect: F=30.97, adjusted *p*<0.001), with a significant group-by-condition interaction (F=3.32, adjusted *p*=0.04; **Supplementary Table S1**). Post-hoc comparisons showed lower perceived stability in participants with visual vertigo across all four standing conditions (all adjusted p≤0.01; **Supplementary Table S2** and **Figure 3D**).

Exploratory analyses showed overall group differences in fear of falling for both visual dependence (F=4.45, *p*=0.04) and visual vertigo (F=12.94, *p*<0.001), with significant group-by-condition interactions (visual dependence: F=4.92, *p*=0.002; visual vertigo: F=8.66, *p*<0.001). Post-hoc comparisons showed greater fear of falling in the high visual dependence group only during eyes-closed on foam, and in participants with visual vertigo during both foam conditions (**Supplementary Table S3**). All findings were robust to additional adjustment for age and sex (**Supplementary Table S4**).

### Prospective 6-month falls: visual dependence and visual vertigo

Six-month follow-up was completed in 97.6% of participants (n=166), of whom 50 participants (30.1%; **Supplementary Table S5**) experienced at least one fall.

In the multivariable model including both visual dependence and visual vertigo, higher visual dependence was independently associated with greater odds of falling over 6 months (adjusted OR 1.25, 95% CI 1.01 to 1.54; *p*=0.04) after adjusting for covariates (age, sex, prior falls, and TUG). In contrast, visual vertigo (VVAS>0 vs 0) was not associated with 6-month falls (adjusted OR 1.41, 95% CI 0.60 to 3.35; *p*=0.43; **Table 3**). A sensitivity analysis additionally adjusting for VOR thresholds yielded broadly similar estimates for visual dependence (adjusted OR 1.25, 95% CI 1.01 to 1.54; *p*=0.04) and visual vertigo (adjusted OR 1.18, 95% CI 0.47 to 2.94; *p*=0.72).

**Table 3.**
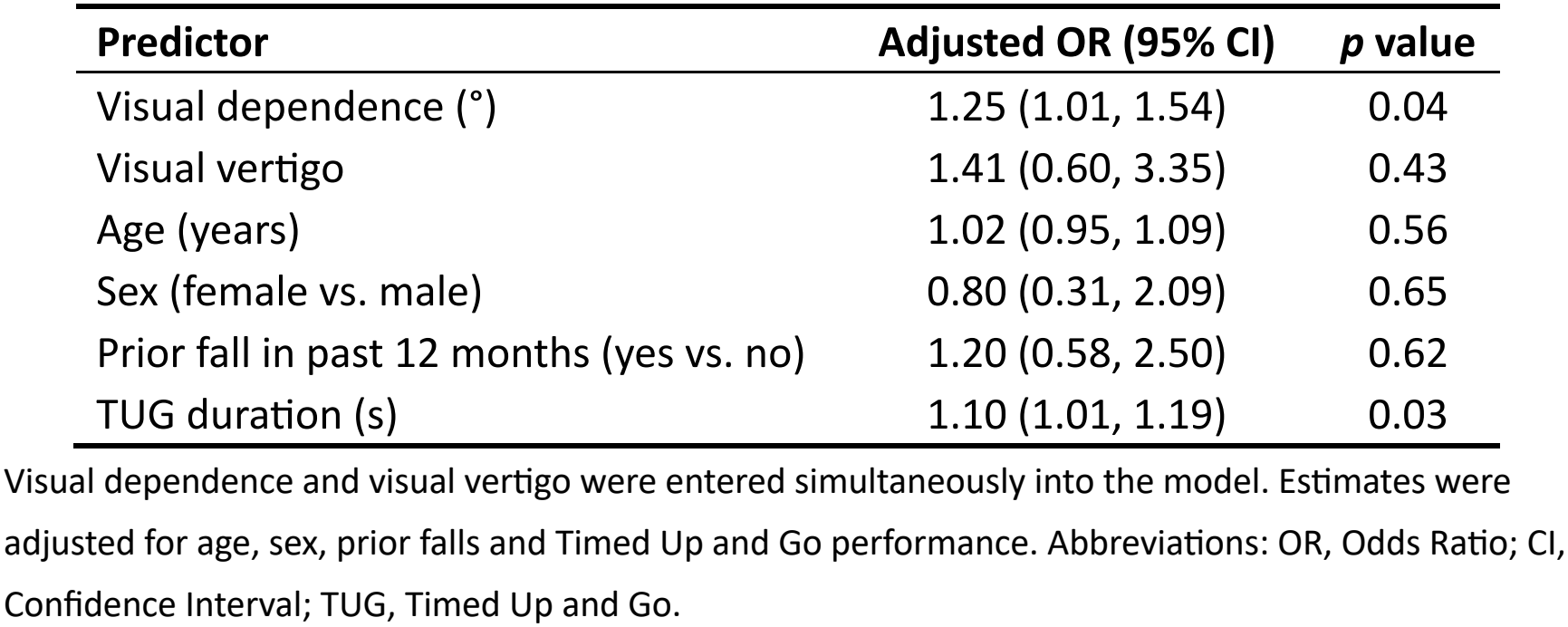
Multivariate logistic regression model for 6-month falls: contributions of visual dependence and visual vertigo.

| **Predictor** | **Adjusted OR (95% CI)** | ***p* value** |
|---|---|---|
| Visual dependence (°) | 1.25 (1.01, 1.54) | 0.04 |
| Visual vertigo | 1.41 (0.60, 3.35) | 0.43 |
| Age (years) | 1.02 (0.95, 1.09) | 0.56 |
| Sex (female vs. male) | 0.80 (0.31, 2.09) | 0.65 |
| Prior fall in past 12 months (yes vs. no) | 1.20 (0.58, 2.50) | 0.62 |
| TUG duration (s) | 1.10 (1.01, 1.19) | 0.03 |

Visual dependence and visual vertigo were entered simultaneously into the model. Estimates were adjusted for age, sex, prior falls and Timed Up and Go performance. Abbreviations: OR, Odds Ratio; CI, Confidence Interval; TUG, Timed Up and Go.

## Discussion

This study provides evidence on the prevalence, correlates, and clinical consequences of visual dependence and visual vertigo in community-dwelling older adults. Visual vertigo symptoms were reported in 19.4% of participants and were independently associated with greater perceived balance vigilance (i.e. conscious attention towards monitoring balance for potential threats), whereas visual dependence was independently associated with older age and female sex. The two measures showed limited overlap and distinct clinical profiles in older adults: longitudinally, visual dependence independently predicted 6-month falls whereas visual vertigo did not; cross-sectionally, visual dependence was associated with greater objective postural sway under sensory challenging conditions (eyes closed, standing on foam), whereas visual vertigo was primarily associated with perceived instability rather than objective sway. Together, this suggests that visual dependence may index a sensory-weighting phenotype linked to objective balance function, whereas visual vertigo may reflect subjective symptom experience.

To our knowledge, no previous studies have specifically quantified the prevalence of visual vertigo in community-dwelling older adults, affecting approximately one in five participants. Notably, most of the (generally healthy) community-dwelling participants with high visual dependence studied in the present work did not report visual vertigo. This contrasts with clinical data from younger and middle-aged vestibular patients for whom visual vertigo is the primary clinical complaint ^14,15^, whereby visually induced dizziness symptoms are interpreted as reflecting increased visual dependence alongside impaired resolution of visual–vestibular/proprioceptive mismatch ^48^. However, consistent with our findings, a recent study of older patients with chronic dizziness (but no peripheral or central vestibular lesion), similarly reported no association between visual vertigo severity and psychophysical measures of visual dependence ^20^. Dissociations between objective psychophysical measures and subjective balance symptoms have also been observed across a range of neurological and vestibular conditions, such as traumatic brain injury ^19,49,50^. One possibility is that subjective awareness remains more closely coupled to objective sensory dysfunction when central sensory–perceptual processing is intact, whereas this relationship may weaken with ageing or following neurological injury or disease ^19,50,51^. In this framework, the limited correspondence between visual dependence and visual vertigo may reflect altered central processing rather than measurement discordance alone. Importantly, this dissociation may have functional relevance, as reflected in their differing associations with postural instability and falls.

The two constructs also showed different clinical correlates and postural stability profiles. Higher visual dependence was independently associated with older age, consistent with age-related reductions in vestibular and proprioceptive reliability ^9,41,52,53^, and direct evidence of greater visual weighting in older adults ^9^. Higher visual dependence was also associated with condition-specific increases in objective sway velocity, particularly during eyes-closed standing on foam, but not with perceived stability. In contrast, visual vertigo was independently associated with greater balance vigilance (i.e. greater attention directed towards monitoring balance for potential threats), poorer perceived stability, and fear of falling, while also showing an association with greater objective sway velocity overall. This aligns with evidence that subjective vestibular symptoms tend to cluster with other subjective symptom measures, whereas psychophysical vestibular measures map more closely onto objective balance outcomes ^50^.

The present findings highlight that symptoms of visual vertigo (as measured through the VVAS) are more closely associated with perceived instability than objective visual dependence or prospective falls. This may be consistent with chronic dizziness disorders in which perceptual, attentional, and affective factors contribute to symptom experience. For example, individuals with Persistent Postural-Perceptual Dizziness (PPPD) report persistent dizziness or unsteadiness, distorted perceptions of postural instability ^54^ and symptoms worsened by complex visual stimuli ^55,56^, despite the absence of identifiable neuro-otological abnormalities. Within PPPD, balance-related hypervigilance has been identified as a key precipitating and perpetuating factor ^57^, with proposed mechanisms suggesting that increased attentional focus on normal postural sway amplifies its perception, which may be interpreted as abnormal or threatening, thereby leading to perceived unsteadiness and dizziness-related symptoms ^37^. A comparable pattern is observed in older adults with chronic idiopathic (“unexplained”) dizziness, who exhibit elevated perceived instability despite relatively preserved static posturography ^22–26,58^. Notably, this group also demonstrates impairments in cognition and lower limb somatosensation, which were also descriptively lower in participants with visual vertigo in the present study (Table 1). The extent to which visual vertigo in community dwelling older adults shares a common neurobiological substrate with idiopathic dizziness remains unknown. Given that idiopathic dizziness in later life has been increasingly associated with subclinical small vessel disease ^22–26,58^, which may disrupt central vestibular and multisensory integration pathways, future research should consider the inclusion of neuroimaging (e.g., MRI) to examine whether central sensory integration processes are associated with visual vertigo in ageing populations.

A key finding of the present study is that higher rod-and-disk visual dependence independently predicted 6-month falls, whereas VVAS-defined visual vertigo did not. Early cross-sectional studies using rod-and-disk (or related visual verticality paradigms) reported greater visual (or visual field) dependence among older fallers than non-fallers both in community ^6,59^ and clinical settings ^7,10^. More recent prospective work has shown that visual field dependence is independently associated with both falls and injurious falls in community-dwelling adults ≥75 years ^8^. The present findings extend this prior work in two important ways. First, they show that the association between visual dependence and falls is also evident in community-dwelling population aged ≥60 years, rather than being restricted to cohorts aged ≥75 years ^8^, and remained significant when controlling for peripheral vestibular function (VOR thresholds). Second, this prospective association was restricted to laboratory-measured visual dependence and was not observed for VVAS-defined visual vertigo.

Although broad, self-reported dizziness (including unsteadiness, or vertigo) has been shown to independently predict prospective falls in older adults ^60^, limited prior work has explored whether specific components of dizziness (such as visual vertigo) show similar associations. In the present study, visual vertigo was not linked to future falls, despite prior research implicating its relevance to balance control ^14,15,61^. The exploratory fear of falling analyses may help explain this finding. Fear was increased in the high visual-dependence group only during eyes-closed standing on foam, where objective sway was also greatest. Participants with visual vertigo reported greater fear during both foam conditions, potentially reflecting a combination of increased postural instability and increased awareness of balance-related threat. Although prior work has reported associations between fear of falling and future falls ^60^, fear may also serve an adaptive role by motivating behavioural adjustments. In individuals with visual vertigo, heightened symptom awareness and threat appraisal may promote avoidance of visually complex or symptom-provoking situations ^62^. In contrast, fear in visual dependence may emerge primarily when instability becomes apparent, which may be less likely to trigger early behaviour adaptation. This interpretation remains speculative and requires prospective testing.

Several limitations should be considered. First, falls were assessed over only 6 months, which was sufficient to observe incident fall events, but longer follow-up would be needed to assess longer-term risk. Second, postural sway was measured during static standing and visual dependence using a laboratory-based rod-and-disk task. This approach may not fully capture the dynamic visual-postural interactions encountered in everyday situations. Rod-and-disk paradigms primarily index the visual influences on perceived verticality ^30^, rather than directly quantifying visual reweighting during postural control ^9^. Approaches assessing visual dependence while standing under moving visual scenes or visually evoked postural perturbation ^9,63^ may better reflect optic-flow driven instability in daily life. Different associations may therefore have been observed had visual dependence been assessed using a balance-specific measure. Third, the cross-sectional assessment of visual dependence, visual vertigo, and postural stability limits causal inference. Fourth, the sample was predominantly female and had a mean age of 75 years, which may limit generalisability to more sex-balanced and younger older-adult populations. Finally, the lack of neuroimaging means that the underlying central mechanisms are inferred rather than directly measured.

From a clinical perspective, our findings suggest that some older adults may have increased visual dependence without reporting overt visual vertigo symptoms, with these individuals likely being at increased risk of falling despite appearing relatively asymptomatic in routine screening (i.e., absent visual vertigo symptoms and exhibiting low scores on commonly used dizziness outcome measures, i.e., DHI). This highlights the value of looking beyond symptom report alone when assessing how balance and sensory impairments may increase fall risk ^64^. Clinicians may infer visual reliance from bedside or functional tests such as the modified Clinical Test of Sensory Interaction on Balance (mCTSIB) ^65^ or subjective visual vertical/bucket test, but whether these measures adequately capture rod-and-disk visual dependence remains uncertain. Future studies could investigate whether simple functional tasks incorporating visual challenges, or brief questionnaire-based approaches, can capture clinically relevant aspects of visual dependence without requiring specialised laboratory equipment.

## Conclusions

Visual dependence and visual vertigo (with a prevalence of ∼20%) are distinct measures in community-dwelling older adults, with different correlates and distinct associations with postural stability and prospective fall risk. Higher visual dependence independently predicted 6-month falls and was associated with greater objective postural sway specifically when visual input was removed and somatosensory cues were degraded. In contrast, visual vertigo was primarily reflected by subjective complaints: greater perceived instability with a smaller, non-condition-specific increase in objective sway, and no increase in fall risk. These findings suggest that distinguishing visual dependence from visual vertigo may enable more specific phenotyping of dizziness-related fall risk in older adults, with visual dependence representing a potentially modifiable objective target for fall prevention and visual vertigo indicating a need to address subjective symptom burden and balance vigilance.

## Data availability

The data that support the findings of this study may be available from the corresponding author upon reasonable request, subject to relevant ethical and institutional approvals. The data are not publicly available because they contain information that could compromise participant privacy.

## Acknowledgements

The authors thank all participants for their time and contribution to this study. ChatGPT (GPT-5.6; OpenAI) was used during manuscript preparation from September to November 2026 to assist with language editing and proofreading. All AI-assisted content was reviewed and verified by the authors, who take full responsibility for the accuracy and integrity of the manuscript.

## Funding

This work was supported by a Lee Family Scholarship awarded to Ms Li and a Wellcome Trust Sir Henry Wellcome Postdoctoral Fellowship awarded to Dr Ellmers (grant 222747/Z/21/Z). Dr Hadi was supported by the NIHR Imperial Biomedical Research Centre (BRC). Dr Smith was supported by a Senior Clinical and Practitioner Research Award (NIHR304608) funded by the National Institute for Health and Care Research (NIHR) and the NIHR Imperial BRC. Dr Seemungal was supported by the UK Medical Research Council, the NIHR Imperial BRC, and the Moulton Foundation.

## Competing interests

The authors report no competing interests.

## Notes

### Competing Interest Statement

The authors have declared no competing interest.

### Author Declarations

The work was approved by East of England - Essex Research Ethics Committee (IRAS ID: 324021).

