## Supplementary Table S1-S5 and Supplementary Figure S1 for "Visual Dependence and Visual Vertigo: Distinct Associations with Balance and Falls in Older Adults"

**Supplementary Table S1. Associations of visual dependence and visual vertigo with sway velocity and perceived stability across standing balance conditions**

| Group | Outcome | Group Effect | | | Condition Effect | | Group*Condition | | |
|---|---|---|---|---|---|---|---|---|---|
| | | **F** | ***p*** | **Holm-adjusted *p*** | **F** | ***p*** | **F** | ***p*** | **Holm-adjusted *p*** |
| VD | Sway velocity | 2.65 | 0.11 | 0.21 | 56.29 | <0.001 | 6.38 | <0.001 | <0.001 |
| VD | Perceived stability | 0.78 | 0.38 | 0.38 | 315.81 | <0.001 | 0.05 | 0.99 | 0.99 |
| VV | Sway velocity | 5.38 | 0.02 | 0.02 | 46.59 | <0.001 | 1.97 | 0.12 | 0.12 |
| VV | Perceived stability | 30.97 | <0.001 | <0.001 | 234.86 | <0.001 | 3.32 | 0.02 | 0.04 |

[*]Holm-adjusted $p$ values were calculated across the two prespecified primary outcomes (sway velocity and perceived stability), separately for the group effects and group-by-condition interactions of visual dependence (VD) and visual vertigo (VV).

Four standing balance conditions comprised eyes open on a firm surface (EO-Firm), eyes closed on a firm surface (EC-Firm), eyes open on foam (EO-Foam), and eyes closed on foam (EC-Foam).

**Supplementary Table S2. Post-hoc comparisons following significant group-by-condition in primary postural stability outcomes**

| Condition | Visual dependence: Sway velocity | | Visual vertigo: Perceived stability | |
|---|---|---|---|---|
| | **Mean difference[a] (95% CI)** | **Holm-adjusted *p*** | **Mean difference[b] (95% CI)** | **Holm-adjusted *p*** |
| EO-Firm | 0.01 (-0.04, 0.06) | 1.00 | -0.71 (-1.27, -0.15) | 0.01 |
| EC-Firm | -0.03 (-0.08, 0.02) | 0.89 | -1.35 (-1.91, -0.79) | <0.001 |
| EO-Foam | 0.004 (-0.05, 0.06) | 1.00 | -1.37 (-1.93, -0.80) | <0.001 |
| EC-Foam | 0.12 (0.07, 0.17) | <0.001 | -1.58 (-2.15, -1.01) | <0.001 |

[a] Mean difference calculated as High VD minus Low VD; [b] Mean difference calculated as participants with with VV minus those without VV.

Post-hoc pairwise comparisons were performed only for significant Holm-adjusted group-by-condition interactions. $p$ values for these comparisons were Holm-adjusted across the four standing conditions separately for each exposure–outcome pair.

EO, eyes open; EC, eyes closed.

### Supplementary Table S3. Exploratory associations of visual dependence and visual vertigo with fear of falling across standing balance conditions

**A. Mixed-effects model results**

| Exposure | Effect | F | $p$ |
| --- | --- | --- | --- |
| **Visual dependence** | Group | 4.45 | 0.04 |
| | Condition | 63.86 | <0.001 |
| | Group*Condition | 4.92 | 0.002 |
| **Visual vertigo** | Group | 12.94 | <0.001 |
| | Condition | 68.18 | <0.001 |
| | Group*Condition | 8.66 | <0.001 |

**B. Post-hoc comparisons**

| Exposure | Condition | Mean difference (95% CI) | Holm-adjusted $p$ |
| --- | --- | --- | --- |
| **Visual dependence** | EO-Firm | 0.12 (-0.43, 0.66) | 1.00 |
| | EC-Firm | 0.09 (-0.45, 0.64) | 1.00 |
| | EO-Foam | 0.32 (-0.23, 0.87) | 0.76 |
| | EC-Foam | 1.15 (0.60, 1.71) | <0.001 |
| **Visual vertigo** | EO-Firm | -0.03 (-0.70, 0.64) | 0.93 |
| | EC-Firm | 0.54 (-0.12, 1.22) | 0.22 |
| | EO-Foam | 1.13 (0.46, 1.81) | 0.003 |
| | EC-Foam | 1.87 (1.20, 2.55) | <0.001 |

Post-hoc between-group comparisons were performed following significant group-by-condition interactions, with Holm adjustment across the four standing conditions separately for each exposure. Mean differences were calculated as High VD minus Low VD and participants with VV minus those without VV. Higher scores indicate greater fear of falling.

EO, eyes open; EC, eyes closed.

### Supplementary Table S4. Age- and sex-adjusted sensitivity analyses of associations of visual dependence and visual vertigo with sway velocity and perceived stability

| Exposure | Outcome | Group effect | | | Group*Condition | | |
| --- | --- | --- | --- | --- | --- | --- | --- |
| | | F | $p$ | Holm-adjusted $p$ | F | $p$ | Holm-adjusted $p$ |
| VD | Sway velocity | 0.79 | 0.37 | 0.75 | 6.44 | <0.001 | <0.001 |
| VD | Perceived stability | 0.03 | 0.86 | 0.86 | 0.05 | 0.99 | 0.99 |
| VV | Sway velocity | 5.93 | 0.02 | 0.02 | 2 | 0.11 | 0.11 |
| VV | Perceived stability | 29.76 | <0.001 | <0.001 | 3.31 | 0.02 | 0.04 |

Holm-adjusted was applied across the two prespecified primary outcomes separately for the group effects and group-by-condition interactions within each exposure.

VD, visual dependence; VV, visual vertigo

**Supplementary Table S5. Baseline characteristics of participants based on 6-month fall (N = 166)**

| **Variable** | **Non-fallers** (n = 116; 69.9%) | **Fallers** (n = 50; 30.1%) | ***p* value**[*] |
| --- | --- | --- | --- |
| **Demographic and health-related variables** | | | |
| Age (years), mean ± SD | 74.46 ± 6.20 | 76.28 ± 5.77 | 0.08 |
| Female sex, n (%) | 97 (83.6%) | 39 (78.0%) | 0.39 |
| BMI ($kg/m^2$), mean ± SD | 25.96 ± 4.75 | 25.10 ± 4.29 | 0.25 |
| Ethnicity: White, n (%) | 111 (95.7%) | 46 (92.0%) | 0.46 |
| Walking exercises ≥1/week, n (%) | 101 (87.1%) | 44 (88.0%) | 0.87 |
| ≥2 comorbidities, n (%) | 52 (44.8%) | 23 (46.0%) | 0.89 |
| Polypharmacy (≥4), n (%) | 24 (20.7%) | 15 (30.0%) | 0.19 |
| **Dizziness and falls-related symptoms** | | | |
| Falls in past 12 months, n (%) | 42 (36.2%) | 24 (48.0%) | 0.15 |
| FES-I score, median (IQR) | 9 (7.5, 11) | 9 (7.75, 11) | 0.25 |
| Balance-VQ score, median (IQR) | 14 (8, 19) | 18 (9.7, 21.2) | 0.06 |
| Dizziness in past 12 months, n (%) | 38 (32.8%) | 16 (32.0%) | 0.92 |
| Orthostatic hypotension, n (%) | 14 (12.1%) | 7 (14.0%) | 0.73 |
| DHI score, median (IQR) | 0 (0, 0) | 0 (0, 6) | 0.63 |
| VVAS>0, n (%) | 19 (16.4%) | 12 (24.0%) | 0.25 |
| **Neuropsychological and sensory function** | | | |
| MoCA score, median (IQR) | 28 (27, 29) | 28 (27, 29) | 0.35 |
| HADS-A score, median (IQR) | 3 (1, 7) | 3 (1, 5) | 0.76 |
| Contrast sensitivity, median (IQR) | 1.95 (1.95, 1.95) | 1.95 (1.65, 1.95) | 0.15 |
| Ankle vibration threshold, median (IQR) | 7.00 (5.00, 8.00) | 6.38 (4.19, 8.00) | 0.11 |
| **Vestibular, balance and functional mobility** | | | |
| VOR threshold (°/s), median (IQR) | 4.14 (2.37, 6.33) | 4.64 (2.51, 7.79) | 0.32 |
| VPT ($°/s^2$), median (IQR) | 1.65 (0.92, 2.46) | 1.89 (0.99, 3.09) | 0.34 |
| Visual dependence (°), mean ± SD | 2.74 ± 1.66 | 3.38 ± 2.02 | 0.03 |
| SVV bias (°), mean ± SD | 0.71±0.63 | 0.85±0.73 | 0.23 |
| TUG duration (s), median (IQR) | 12.16 (10.30, 14.50) | 13.06 (11.13, 14.67) | 0.02 |
| 5-times Sit-to-Stand (s), median (IQR) | 16.52 (13.54, 19.41) | 16.77 (14.96, 20.07) | 0.03 |
| Sway velocity, eyes-open foam (m/s), median (IQR) | 0.16 (0.10, 0.21) | 0.16 (0.12, 0.22) | 0.12 |
| Sway velocity, eyes-closed foam (m/s), median (IQR) | 0.26 (0.18, 0.39) | 0.23 (0.14, 0.46) | 0.67 |

[*]P values are descriptive and were not adjusted for multiple comparisons.

Abbreviations: BMI, Body Mass Index; FES-I, Falls Efficacy Scale–International; Balance-VQ, Balance Vigilance Questionnaire; DHI, Dizziness Handicap Inventory; VVAS, Visual Vertigo Analogue Scale; MoCA, Montreal Cognitive Assessment; HADS-A, Hospital Anxiety and Depression Scale – Anxiety subscale; VOR, Vestibulo-ocular reflex; VPT, vestibular perceptual threshold; SVV, subjective visual vertical; TUG, Timed Up and Go; EO, eyes open; EC, eyes closed.

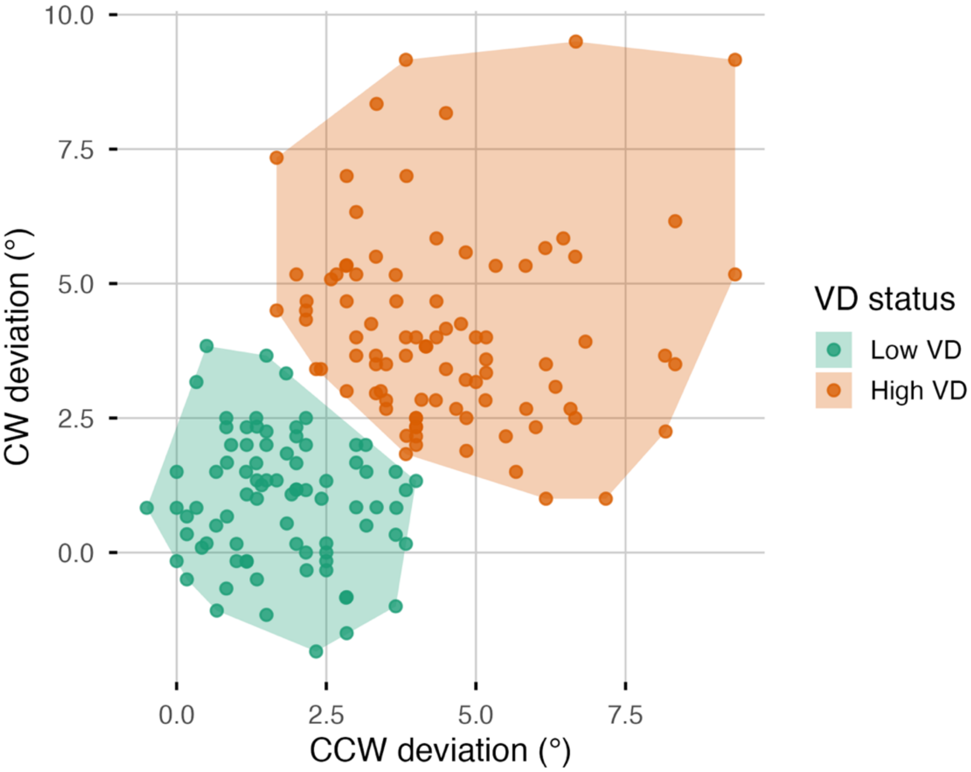


**Supplementary Figure S1. Clustering plot based on CW and CCW visual dependence**

Clustering plot based on clockwise (CW) and counterclockwise (CCW) visual dependence deviations. CW and CCW indicate the subjective visual vertical deviation measured during clockwise and counterclockwise rod-and-disk rotation, respectively. Points represent individual participants.
